# The Mental Health and Well-Being Survey in the *All of Us* Research Program: Phenotype Prevalence, Comorbidities, and Comparison to Electronic Health Record Phenotyping

**DOI:** 10.64898/2026.12.21.26371138

**Authors:** Yu Zhou, Karmel W. Choi, Yingzhe Zhang, Jennifer Adjemian, Ashley Green, Genevieve W. Ellsworth, Amy Rose Price, Jordan W. Smoller

## Abstract

The *All of Us* Research Program is a large-scale longitudinal cohort study enrolling 1 million participants across the United States and providing a multimodal research resource to advance precision medicine. Recognizing the importance of mental health to overall health, *All of Us* launched a pair of Mental Health and Well-Being (MHWB) surveys covering psychiatric disorders, personality, and well-being to participants beginning in 2023. Here, we describe the respondent characteristics based on the initial release of MHWB survey data for 110,476 *All of Us* participants to advance the use of this resource for epidemiological and genetic studies. Of the 10 major psychiatric conditions examined, 51% of respondents reported the presence of at least one. Comorbidity was common, seen in 61% of those with at least one of the 10 conditions. Among participants for whom both MHWB survey and electronic health record (EHR) data were available, mental health conditions were more commonly detected by survey; for some phenotypes (e.g. suicide ideation or attempt) this difference was marked. We define and present data on the prevalence and comorbidity of 10 psychiatric conditions from the MHWB survey, and evaluate their concordance with EHR-based definitions. Using major depressive disorder as an illustration, we find that both MHWB and EHR-defined phenotypes are significantly heritable and strongly genetically correlated with case-control data from independent large-scale genomic studies of depression, supporting the biological validity of the phenotypes ascertained in *All of Us.* In sum, the *All of Us* MHWB provides a rich resource for genetic and epidemiological studies of mental health conditions by the research community and its value will continue to grow as more data become available.

## INTRODUCTION

The importance of mental health and psychiatric conditions to overall health and well-being is well-established. In recent years, large-scale cohort data resources including the UK Biobank^1^, FinnGen^2^, ABCD^3^, and others have enabled advances in psychiatric research by providing access to multimodal data to the research community. The largest and most diverse such study in the United States is the *All of Us* Research Program (*All of Us*). *All of Us* is a longitudinal cohort study that aims to enroll over one million participants across the United States, with the goal of advancing precision medicine and improving population health. *All of Us* is designed to accelerate research in all areas of health and medicine, with a focus on efforts to engage communities and populations with less opportunities to participate in research (e.g., older adults, rural populations, individuals with less access to healthcare). Details of the *All of Us* program’s recruitment efforts and data types have been reported previously^4^.

A major source of health-related information derives from participant-provided information via surveys. In 2023, *All of Us* launched a pair of Mental Health and Well-being (MHWB) self-report surveys to assess symptoms of common psychiatric conditions and related domains. The design and implementation of the MHWB surveys is described elsewhere. As data from these surveys represent a major resource for the research community, we sought to answer the following questions: How representative are survey participants of the full *All of Us* research cohort? What is the prevalence of major psychiatric conditions identified by this survey? How does the prevalence of survey-derived mental health phenotypes compare with those captured in *All of Us* EHR data and with survey-derived mental health phenotypes in the widely-used UK Biobank?

In this study, we aimed to compare the representativeness of the MHWB respondent cohort against the broader *All of Us* cohort based on sociodemographic characteristics. We also sought to determine the prevalence and intercorrelations of major psychiatric conditions assessed by the MHWB. Furthermore, we evaluated the concordance and discordance of survey-based cases with those identified using electronic health records (EHR), and the demographic, clinical, and genetic characteristics of concordance versus discordant cases, with a focus on major depressive disorder. Our overarching goal is to highlight the value of the MHWB surveys for clinical and genetic research.

## METHODS

### Survey development and deployment

Details on MHWB survey development and deployment are described in a forthcoming publication. In brief, the MHWB surveys were developed by an expert *All of Us* task force through a systematic process in which over 600 scales and measures across broad mental health domains were initially identified and underwent extensive evaluation by task force members with regards to key features (e.g., mode of administration, length, duration, time frame, use in other cohorts). Brief validated measures that could be self-administered and were non-proprietary were prioritized, especially those that harmonized with other large-scale studies and efforts (e.g., UK Biobank^1^, the PhenX toolkit, and the World Mental Health Surveys^5^). Some measures were lightly modified for the *All of Us* population, followed by cognitive and online survey testing with users. To minimize participant burden, the final surveys were administered in two thematically distinct sections: (A) the Emotional Health History and Well-Being Survey (consisting of 46-93 questions depending on branching logic) and (B) the Behavioral Health and Personality Survey (consisting of 35-55 questions depending on branching logic). The MHWB surveys were launched through the *All of Us* Participant Portal on July 13, 2023. Data from the MHWB surveys began to be released in 2025 and can be linked to other data types (e.g., surveys, genomic data, wearable device data, and EHR data).

### Accessing MHWB survey data

The content of the MHWB surveys can be viewed online: https://www.researchallofus.org/data-tools/survey-explorer (see **Supplementary Methods**). Aggregated summaries of responses to the MHWB survey questions, along with their corresponding concept IDs and answer concept IDs, are publicly available via an interactive browser. In addition, the individual-level data can be accessed in the *All of Us* Researcher Workbench at https://www.researchallofus.org/data-tools/workbench.

### MHWB measures

The MHWB surveys measure lifetime and/or current symptoms across a range of psychiatric conditions. For this paper, we focused on ten major psychiatric phenotypes in the analytic sample: major depressive disorder (MDD), bipolar disorder (BD), generalized anxiety disorder (GAD), post-traumatic stress disorder (PTSD), panic disorder, obsessive-compulsive disorder (OCD), psychotic-like experiences, ADHD, lifetime suicide attempt, and lifetime suicidal ideation. ADHD and PTSD were assessed based solely on current symptoms (within the past month) using self-report scales^6^.

**Table 0.** Mental Health and Well-Being survey measures included in this study.

| **Domain** | **Number of items** | **Timeframes** |
|---|---|---|
| **A) Emotional Health History and Well-Being** |  |  |
| Depression | 39 | Lifetime |
| Suicidal ideation; behavior | 6 | Lifetime |
| PTSD | 6 | Recent |
| Generalized anxiety disorder | 18 | Lifetime |
| **B) Behavioral Health and Personality** |  |  |
| Bipolar Disorder | 6 | Lifetime |
| Adult ADHD | 6 | Recent |
| Panic Disorder | 5 | Lifetime |
| Psychotic-like experiences | 11 | Lifetime |
| Obsessive compulsive disorder | 4 | Lifetime |

### Phenotype classifications

We defined case-control status for each of these lifetime and/or current phenotypes using established scoring schemes where available and clinically-informed criteria otherwise (see **Supplementary Methods**). For example, lifetime MDD cases were defined based on individuals endorsing 5 out of 8 possible symptoms (including at least depressed mood or anhedonia); reporting such symptoms lasted at least most of the day, occurred at least almost everyday, and interfered at least somewhat; and no self-reported lifetime mania symptoms.

If participants completed multiple submissions of the survey at different times (N=14-29 depending on the phenotype), we retained the instance with the greatest number of completed questions. If multiple responses to the same question were available within a single submission, we preserved the response most closely aligned with case definition, i.e., if relevant symptom was endorsed as ‘yes’ across any of the multiple responses, then the item was scored as ‘yes’. For the symptom scales (for PTSD, ADHD), participants were excluded if they completed fewer than 3 of 6 items on the PTSD Checklist-6 (PCL-6)^7^ or Adult ADHD Self-Report Scale (ASRS v1.1)^6^. For the sample of remaining participants, missing items were imputed using the sample mean of that item, and the total score was calculated by summing all items to match the standard clinical scale.

Participants were included in analyses of specific phenotypes if they completed at least one relevant survey question related to that phenotype. For example, for lifetime MDD, participants were included in the lifetime MDD cohort if they answered any of the 8 measured symptoms or 4 severity and duration assessment questions, suggesting they had the opportunity to view and complete this section.

### Statistical analyses

Our analytic sample included *All of Us* participants with demographic data who completed the *All of Us* Basics survey^8^ at enrollment and provided data on at least one MHWB survey (n=110,476). First, we generated descriptive statistics comparing the sociodemographic characteristics of respondents (those who completed at least one of the two MHWB surveys) versus non-respondents to the survey. We calculated means and standard deviations for continuous variables, and counts and percentages for categorical variables. We conducted Chi-square tests to identify statistically significant differences between non-respondents and respondents.

Second, to estimate the prevalence of major psychiatric phenotypes, we defined lifetime and/or current status for each phenotype using established criteria (described in detail in **Supplementary Methods**). We also identified the number of participants who met criteria for multiple conditions. Phi correlations were computed to assess relationships among the 10 case-control phenotypes.

Third, to evaluate concordance between survey measures and EHR data, we examined the subset of 62,646 survey participants with linked EHR data (57% of the overall analytic sample) and compared the prevalence of survey-assessed psychiatric phenotypes with the prevalence of their corresponding EHR-identified phenotypes. EHR-identified phenotype cases were defined based on the presence of two or more ICD codes within corresponding Phecodes (e.g., phecode MB_286.2 for MDD; the full list of phecodes and their corresponding ICD codes, based on the phecode map X, are listed in **Supplementary Methods**), with non-cases having zero relevant ICD codes. Among participants with both survey and EHR data, we then quantified how many survey-based cases were captured via EHR, and vice versa, to compute sensitivity and specificity for the survey and EHR definitions, respectively. We assessed concordance between survey and EHR cases by calculating Cohen’s Kappa coefficient. This statistic measures the level of agreement beyond what would be expected by chance. High Kappa values (>0.6) indicate strong agreement, while values between 0.21 and 0.40 were considered fair agreement.

Fourth, to inform decisions about the implications of leveraging different phenotype definitions (survey- versus EHR-based) for future genetic and epidemiological studies, we examined (within the sub-sample of 62,646 participants with both MHWB survey and linked EHR data) how demographic and EHR features differed among individuals who met criteria for each target phenotype: (1) across both survey and EHR (*concordant cases*), (2) via survey only (*survey-only cases*), and (3) via EHR only (*EHR-only cases*). Groups were compared using chi-square tests for categorical variables and analysis of variance for continuous variables, by age, sex, self-identified race/ethnicity, as well as the number of socioeconomic risk factors (defined by the unweighted sum of four binary indicators from the Basics survey: no education beyond high school; income <25k; unemployment; lack of insurance); psychiatric comorbidities (defined as the number of survey-based psychiatric phenotypes each individual met criteria for); overall diagnostic burden (defined as the number of diagnostic codes normalized by available record length); and psychiatric diagnostic burden (defined as the number of F codes normalized by available record length).

Finally, we conducted genome-wide association studies (GWAS) for both survey-based and EHR-based depression phenotypes. For the primary analyses, we restricted the sample to participants of European genetic ancestry to enable validation via genetic correlation. After quality control, 222,271 individuals were retained. To leverage the diverse sample available in the All of Us Research Program, we also conducted pooled cross-ancestry GWAS, retaining 384,246 individuals for analysis. This approach incorporated a more ancestrally diverse population while increasing statistical power^9^, thereby strengthening the generalizability and broader applicability of our findings across populations. Samples flagged for quality issues or relatedness were excluded based on the *All of Us* Research Program release^10^, which identified related pairs with kinship scores >0.1. Principal components (PCs) were computed within the European ancestry subgroup using an unrelated subset and high-quality variants. Variants were retained in the principal components analysis if they met the following criteria: outside the major histocompatibility complex region, SNP call rate > 0.9, minor allele frequency (MAF) ≥0.05, non-ambiguous and biallelic, and linkage disequilibrium (LD) pruned (r2 <0.1 in a 200-SNP window sliding by 100 SNPs). For variant-level quality control included in the GWAS analyses, we excluded flagged and multiallelic variants, as well as variants with MAF < 0.005, call rate < 0.9, or Hardy–Weinberg equilibrium (HWE) P < 1 × 10⁻¹⁰. After filtering, 9,563,090 autosomal variants were included in GWAS analyses. GWAS was conducted for both survey-based and EHR-based depression phenotypes using logistic regression in PLINK 2.0^11^. The analytic sample of European-ancestry included 13,484 cases/40,312 controls for survey-based depression and 32,696 cases/113,986 controls for EHR-based depression. Cross-ancestry samples included 16,810 cases/50,907 controls and 54,673 cases/207,490 controls, respectively. Covariates included age, sex, and the top ten ancestry PCs. Using GWAS summary statistics from European ancestry samples, we performed linkage disequilibrium score (LDSC) regression^12^ with 1000 Genomes European reference data to estimate heritability and genetic correlations between the two depression phenotypes and with the most recent large-scale depression GWAS^13^. Genomic risk loci were defined using the FUMA web platform^14^, using 1000 Genomes reference European ancestry and All panel respectively. Lead SNPs were identified based on a significance threshold of P < 1 × 10⁻⁵ and independence (r2 < 0.1). Identified loci were systematically cross-referenced with the NHGRI-EBI GWAS Catalog to annotate lead SNPs with previously reported associations maintaining the same significance threshold.

## RESULTS

### Descriptive characteristics and representativeness of MHWB survey respondents

As shown in **Table 1**, survey respondents differed from non-respondents along several sociodemographic characteristics. Specifically, respondents were more likely to be older (Respondents with the mean age of 58.8 years versus 52.7 years for Non-Respondents), female, White, and to have higher levels of educational attainment and income (all P < 0.001).

**Table 1.**
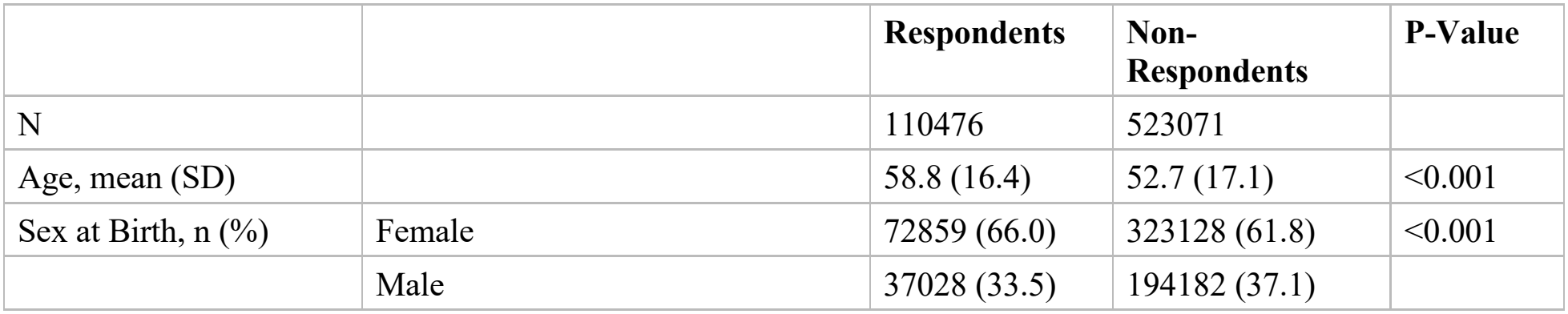
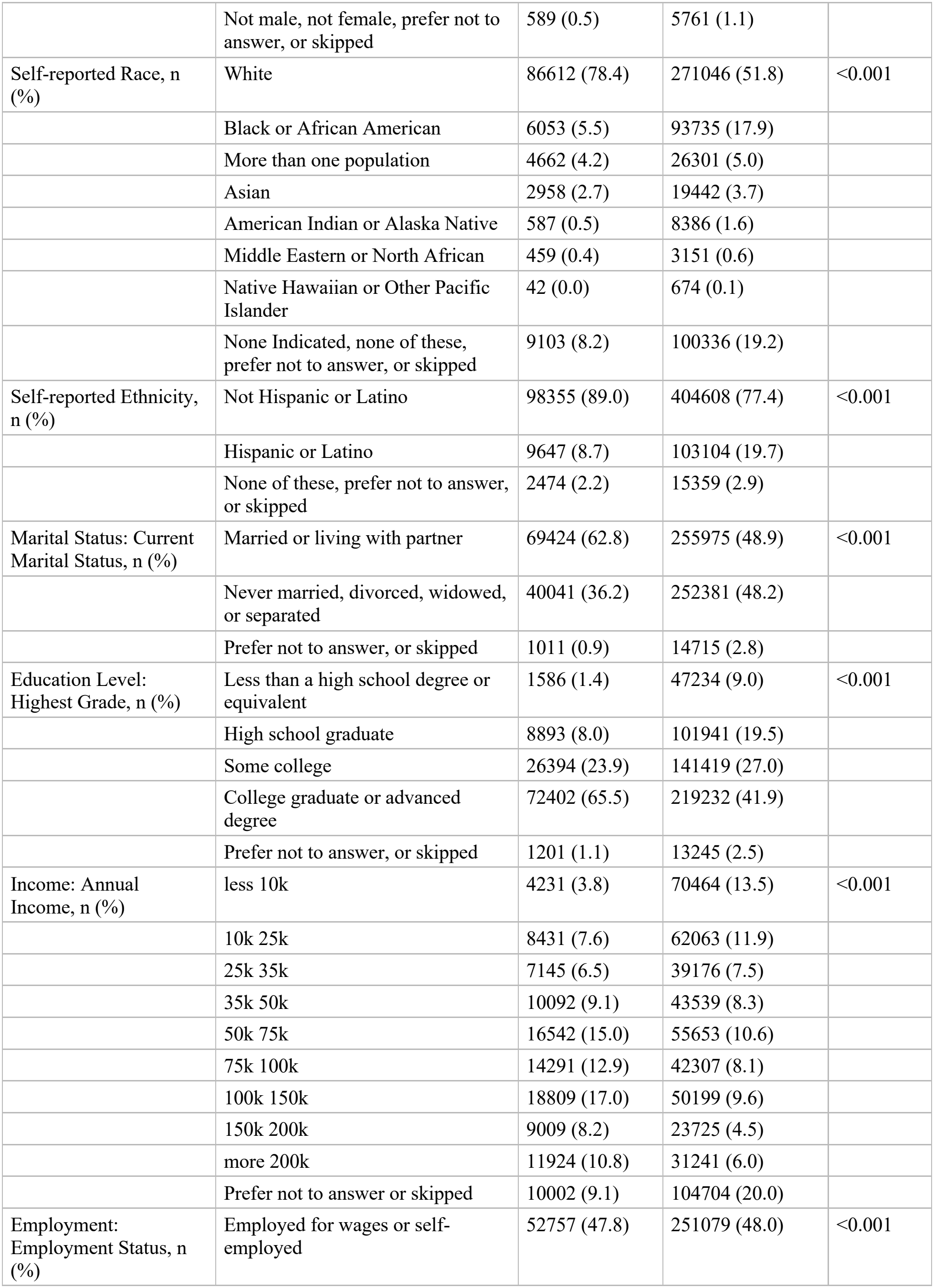
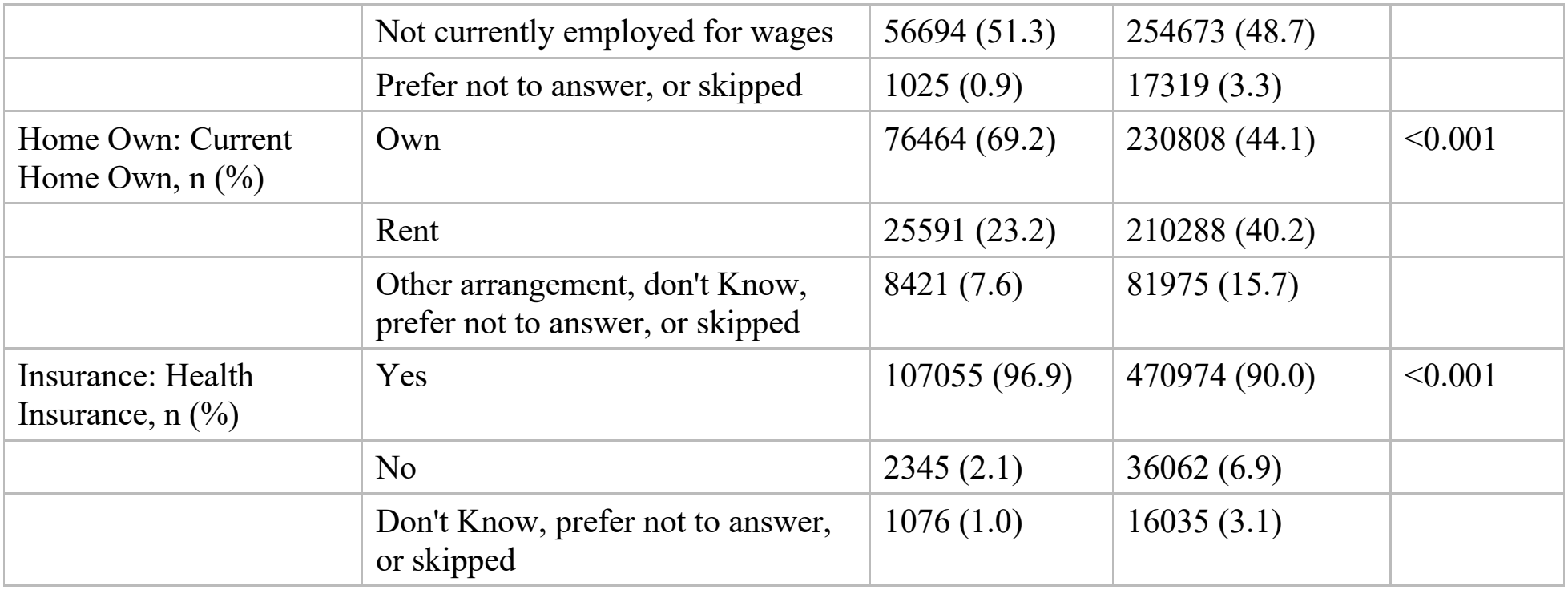
Sociodemographic characteristics of *All of Us* participants based on MHWB survey response.

|  |  | **Respondents** | **Non-Respondents** | **P-Value** |
|---|---|---|---|---|
| N |  | 110476 | 523071 |  |
| Age, mean (SD) |  | 58.8 (16.4) | 52.7 (17.1) | <0.001 |
| Sex at Birth, n (%) | Female | 72859 (66.0) | 323128 (61.8) | <0.001 |
|  | Male | 37028 (33.5) | 194182 (37.1) |  |
|  | Not male, not female, prefer not to answer, or skipped | 589 (0.5) | 5761 (1.1) |  |
| Self-reported Race, n (%) | White | 86612 (78.4) | 271046 (51.8) | <0.001 |
|  | Black or African American | 6053 (5.5) | 93735 (17.9) |  |
|  | More than one population | 4662 (4.2) | 26301 (5.0) |  |
|  | Asian | 2958 (2.7) | 19442 (3.7) |  |
|  | American Indian or Alaska Native | 587 (0.5) | 8386 (1.6) |  |
|  | Middle Eastern or North African | 459 (0.4) | 3151 (0.6) |  |
|  | Native Hawaiian or Other Pacific Islander | 42 (0.0) | 674 (0.1) |  |
|  | None Indicated, none of these, prefer not to answer, or skipped | 9103 (8.2) | 100336 (19.2) |  |
| Self-reported Ethnicity, n (%) | Not Hispanic or Latino | 98355 (89.0) | 404608 (77.4) | <0.001 |
|  | Hispanic or Latino | 9647 (8.7) | 103104 (19.7) |  |
|  | None of these, prefer not to answer, or skipped | 2474 (2.2) | 15359 (2.9) |  |
| Marital Status: Current Marital Status, n (%) | Married or living with partner | 69424 (62.8) | 255975 (48.9) | <0.001 |
|  | Never married, divorced, widowed, or separated | 40041 (36.2) | 252381 (48.2) |  |
|  | Prefer not to answer, or skipped | 1011 (0.9) | 14715 (2.8) |  |
| Education Level: Highest Grade, n (%) | Less than a high school degree or equivalent | 1586 (1.4) | 47234 (9.0) | <0.001 |
|  | High school graduate | 8893 (8.0) | 101941 (19.5) |  |
|  | Some college | 26394 (23.9) | 141419 (27.0) |  |
|  | College graduate or advanced degree | 72402 (65.5) | 219232 (41.9) |  |
|  | Prefer not to answer, or skipped | 1201 (1.1) | 13245 (2.5) |  |
| Income: Annual Income, n (%) | less 10k | 4231 (3.8) | 70464 (13.5) | <0.001 |
|  | 10k 25k | 8431 (7.6) | 62063 (11.9) |  |
|  | 25k 35k | 7145 (6.5) | 39176 (7.5) |  |
|  | 35k 50k | 10092 (9.1) | 43539 (8.3) |  |
|  | 50k 75k | 16542 (15.0) | 55653 (10.6) |  |
|  | 75k 100k | 14291 (12.9) | 42307 (8.1) |  |
|  | 100k 150k | 18809 (17.0) | 50199 (9.6) |  |
|  | 150k 200k | 9009 (8.2) | 23725 (4.5) |  |
|  | more 200k | 11924 (10.8) | 31241 (6.0) |  |
|  | Prefer not to answer or skipped | 10002 (9.1) | 104704 (20.0) |  |
| Employment: Employment Status, n (%) | Employed for wages or self-employed | 52757 (47.8) | 251079 (48.0) | <0.001 |
|  | Not currently employed for wages | 56694 (51.3) | 254673 (48.7) |  |
|  | Prefer not to answer, or skipped | 1025 (0.9) | 17319 (3.3) |  |
| Home Own: Current Home Own, n (%) | Own | 76464 (69.2) | 230808 (44.1) | <0.001 |
|  | Rent | 25591 (23.2) | 210288 (40.2) |  |
|  | Other arrangement, don't Know, prefer not to answer, or skipped | 8421 (7.6) | 81975 (15.7) |  |
| Insurance: Health Insurance, n (%) | Yes | 107055 (96.9) | 470974 (90.0) | <0.001 |
|  | No | 2345 (2.1) | 36062 (6.9) |  |
|  | Don't Know, prefer not to answer, or skipped | 1076 (1.0) | 16035 (3.1) |  |

### Prevalence and intercorrelations of survey-based psychiatric phenotypes

Across the 10 psychiatric phenotypes (**Table 2**), 51% of respondents met defined criteria for the current or lifetime prevalence of at least one. The most commonly endorsed were lifetime suicidal ideation (33.4%), lifetime major depressive disorder (25.2%), and recent post-traumatic stress disorder (19.9%), and the least common were lifetime bipolar disorder and psychotic-like experiences (2.5%-3.3%). When compared to survey-based estimates from the UK Biobank mental health survey^15^ (**Table 2**), prevalence rates were on average higher in the MHWB respondents (e.g., 9.7% versus 7% for GAD, 13.1% versus 4% for panic disorder). When comparing these numbers against the nationally representative U.S. cohorts (**Table 2**), most psychiatric conditions showed higher prevalence in the *All of Us* sample than estimates from the 2001-2003 National Comorbidity Survey Replication (NCS-R^16^)(e.g., 25.2% versus 16.6% for MDD), except for bipolar disorder (e.g., 2.5% versus 3.9% for bipolar disorder) or the 2012-2013 wave of the National Epidemiologic Survey on Alcohol and Related Conditions-III (NESARC-III^17^). We include UK Biobank for comparison because both are large volunteer-based cohorts that integrate survey, genomic, and EHR data, and the MHWB measures were deliberately harmonized with UK Biobank items.

**Table 2.** Prevalence of survey and EHR-based psychiatric conditions.

|  | **AoU Survey** | **AoU EHR** |  | **External** |  |  |
| **Phenotype** | **Survey-Defined (Survey Sample) (N=see footnote)** | **EHR-Defined (Survey Sample) (N=62,646)** | **EHR-Defined (Full All of Us Sample) (N=344,321)** | **UK Biobank Estimates** | **National Estimates (NCS-R)** | **National Estimates (NESARC)** |
|---|---|---|---|---|---|---|
| Major Depressive Disorder | 25.2% | 18.7% | 19.7% | 24%<sup>18</sup> | 16.6%<sup>16</sup> | 20.6%<sup>17</sup> |
| Bipolar Disorder | 2.5% | 2.0% | 3.2% | 2%<sup>18</sup> | 3.9%<sup>16</sup> | 2.1%<sup>19</sup> |
| Generalized Anxiety Disorder | 9.7% | 8.6% | 7.6% | 7%<sup>18</sup> | 5.7%<sup>16</sup> | 4.1%<sup>20</sup> |
| Post-Traumatic Stress Disorder (recent) | 19.9% | 4.3% | 4.8% | 6%<sup>18</sup> | 3.5%<sup>21</sup> | 4.7%<sup>22</sup> |
| Panic Disorder | 13.1% | 2.4% | 2.7% | 4%<sup>23</sup> | 4.7%<sup>16</sup> | - |
| Obsessive-Compulsive Disorder | 9.3% | 0.8% | 0.7% | - | 1.6%<sup>16</sup> | - |
| Psychotic-like Experiences | 3.3% | 0.6% | 1.2% | 5%<sup>18</sup> | 9.1%<sup>24</sup> | - |
| ADHD (recent) | 16.3% | 2.8% | 2.6% | - | - | - |
| Suicidal Ideation | 33.4% | 1.1% | 2.4% | 11.3%<sup>25</sup>/ 13.6%<sup>26</sup> | 15.6%<sup>27</sup> | - |
| Suicide Attempt | 10.1% | 0.3% | 0.5% | 2.2%<sup>28</sup> | 5%<sup>27</sup> | 5.2%<sup>29</sup> |

*Note: Exact survey cohort sample sizes are phenotype-specific, based on participants who completed at least one relevant survey question for that phenotype. Sample sizes are: Major Depressive Disorder: N=98,542; Bipolar Disorder: N=95,662; Generalized Anxiety Disorder: N=98,542; Post-Traumatic Stress Disorder: N=79,569; Panic Disorder: N=95,662; Obsessive-Compulsive Disorder: N=95,662; Psychotic-like Experiences: N=95,662; ADHD: N=95,662; Suicidal Ideation: N=98,542; Suicide Attempt: N=98,542. All case-control phenotypes were based on lifetime criteria as defined in Supplementary Methods, except PTSD and ADHD which were only measured using recent symptoms. Prevalences of EHR-identified phenotypes for all All of Us participants with EHR data, unrestricted by survey participation, are provided. External estimates are not uniformly like-for-like with the All of Us definitions. UK Biobank estimates are symptom-based rather than ICD-derived and are drawn from the Mental Health Questionnaire responder cohort. For Suicide Ideation, the UK Biobank item measured passive ideation (life not worth living) and does not include self-harm ideation, which was separately measured; the two UK Biobank figures are for the same item as collected in the 2022–2023 mental well-being follow-up (11.3%) and the 2016–2017 Mental Health Questionnaire (13.6%). For PTSD, the NCS-R and NESARC-III figures are past-year. For bipolar disorder, the NESARC-III figure is for bipolar I disorder specifically. The NCS-R suicidal ideation and suicide attempt figures are the lifetime U.S. estimates reported within the World Mental Health surveys. The NCS-R psychotic-like experiences figure reflects endorsement of the nonaffective psychosis screening items rather than clinician-confirmed diagnosis. The generalized anxiety disorder figure in the NESARC column is the lifetime estimate from NESARC Waves 1–2 (DSM-IV); the remaining NESARC figures are from NESARC-III (DSM-5).*

Of participants who met criteria for at least one condition, the majority (61%) met criteria for more than one condition (**Figure 1**). All phenotypes showed statistically significant positive inter-correlations (phi-correlation test, P < 0.001 for all pairs), with the exception of MDD and BD (**Figure 2**). The strongest positive correlation appeared between lifetime suicide attempt and suicidal ideation (r = 0.47, P < 0.001). As expected, MDD and BD demonstrated a negative correlation (r = −0.08, P = 0.07).

**Figure 1.**
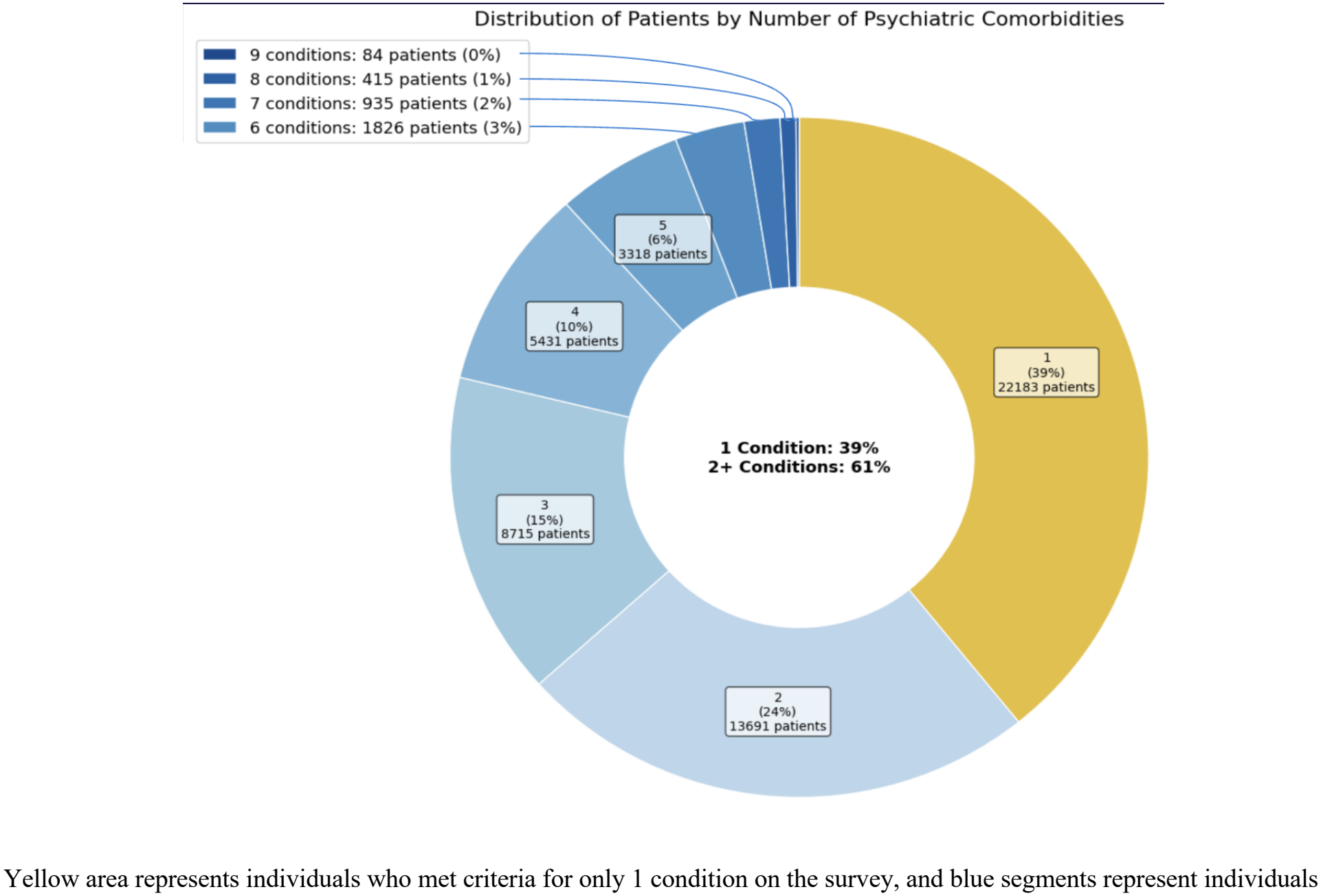
Distribution of phenotypic comorbidity in the MHWB surveys, among participants with at least one phenotype. Yellow area represents individuals who met criteria for only 1 condition on the survey, and blue segments represent individuals who met criteria for more than 1 condition on the survey.

**Figure 2.**
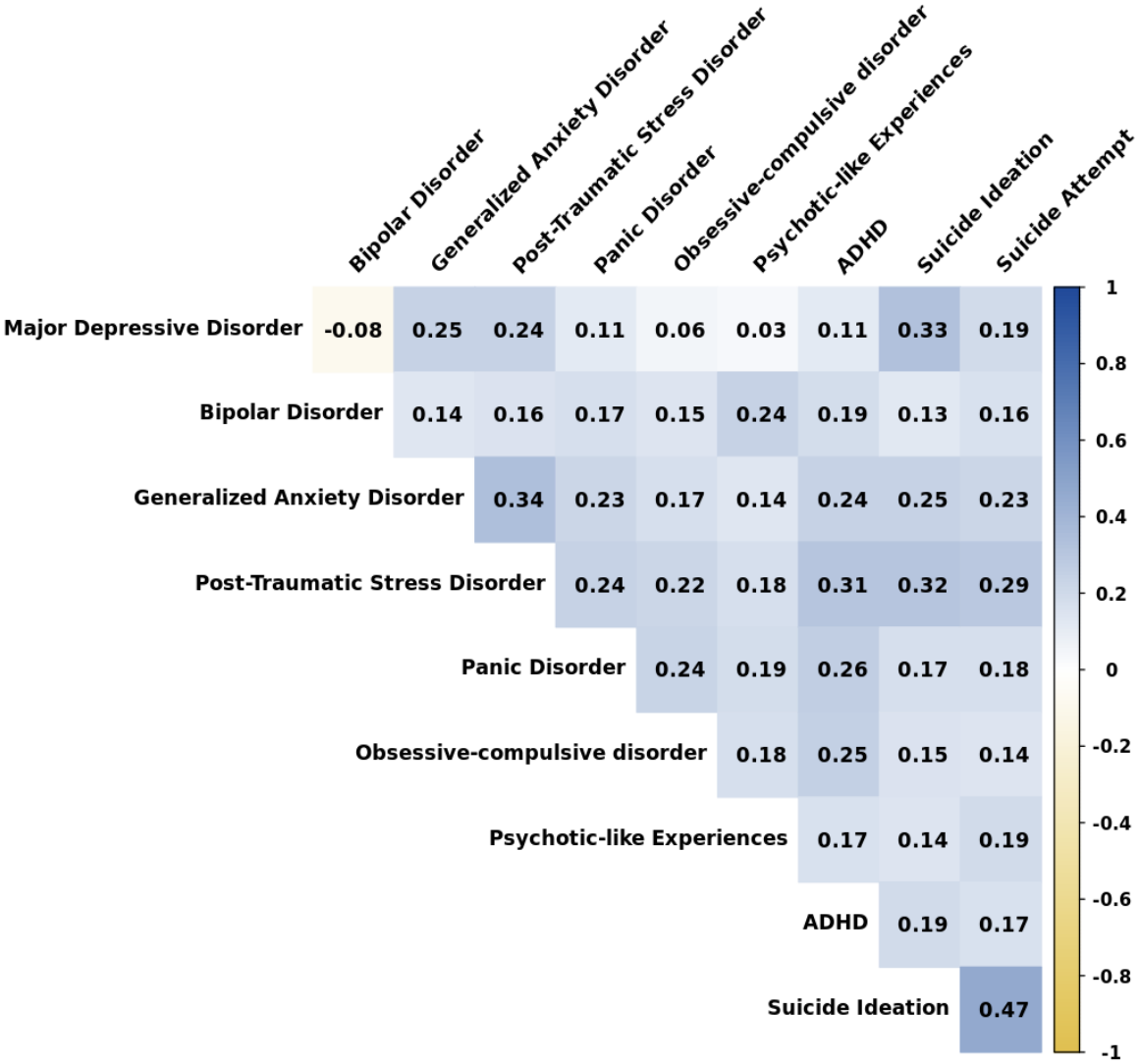
Correlation heatmap of survey-based psychiatric conditions.

### Concordance between survey-based and EHR-identified psychiatric conditions

Among the 10 phenotypes studied, survey-defined prevalence tended to be greater in magnitude than that captured by EHR (**Table 2**). We found relatively similar prevalence of survey-based and EHR-identified cases for bipolar disorder (which often involves medical treatment: 2.5% versus 2%), MDD (25.2% versus 18.7%) and GAD (9.7% versus 8.6%), but marked discrepancies for PTSD (19.9% versus 4.3%), OCD (9.3% versus 0.8%), ADHD (16.3% versus 2.8%), suicidal ideation (33.4% versus 1.1%) and suicide attempt (10.1% versus 0.3%).

Survey- and EHR-based phenotypes showed only modest concordance by Cohen’s kappa (less than 0.4 for all 10 phenotypes) (**Table 3**). Using MDD as an example, we found the concordance of cases identified by each method was limited. When survey responses were taken to be ground truth, the sensitivity of EHR diagnosis was 32.7%; conversely, considering EHR diagnosis as ground truth, the sensitivity of survey-defined MDD was 43%.

**Table 3.**
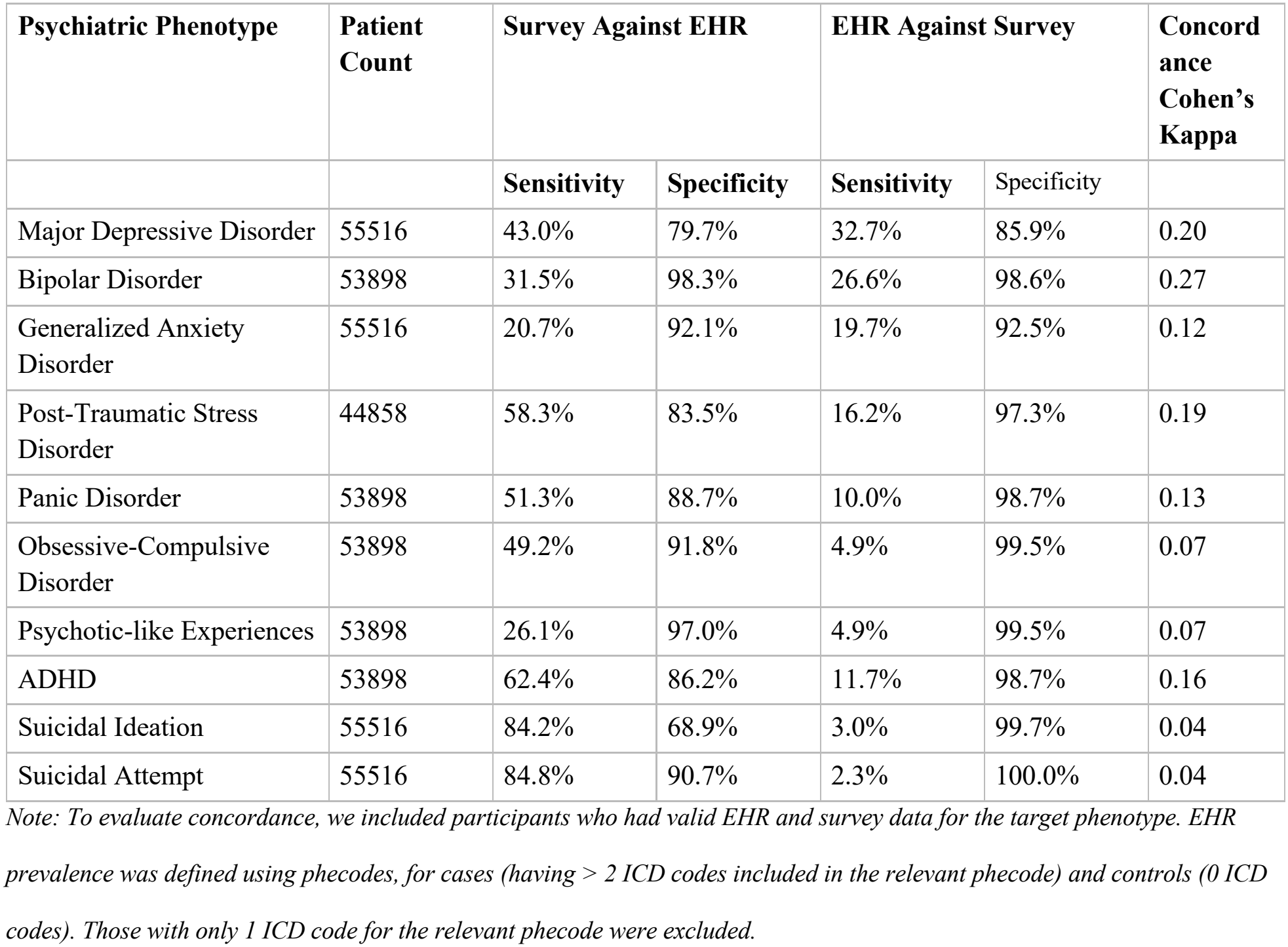
Metrics Related to Concordance of Survey and EHR Phenotype Definitions.

| **Psychiatric Phenotype** | **Patient Count** | **Survey Against EHR** |  | **EHR Against Survey** |  | **Concordance Cohen’s Kappa** |
|  |  | **Sensitivity** | **Specificity** | **Sensitivity** | Specificity |  |
|---|---|---|---|---|---|---|
| Major Depressive Disorder | 55516 | 43.0% | 79.7% | 32.7% | 85.9% | 0.20 |
| Bipolar Disorder | 53898 | 31.5% | 98.3% | 26.6% | 98.6% | 0.27 |
| Generalized Anxiety Disorder | 55516 | 20.7% | 92.1% | 19.7% | 92.5% | 0.12 |
| Post-Traumatic Stress Disorder | 44858 | 58.3% | 83.5% | 16.2% | 97.3% | 0.19 |
| Panic Disorder | 53898 | 51.3% | 88.7% | 10.0% | 98.7% | 0.13 |
| Obsessive-Compulsive Disorder | 53898 | 49.2% | 91.8% | 4.9% | 99.5% | 0.07 |
| Psychotic-like Experiences | 53898 | 26.1% | 97.0% | 4.9% | 99.5% | 0.07 |
| ADHD | 53898 | 62.4% | 86.2% | 11.7% | 98.7% | 0.16 |
| Suicidal Ideation | 55516 | 84.2% | 68.9% | 3.0% | 99.7% | 0.04 |
| Suicidal Attempt | 55516 | 84.8% | 90.7% | 2.3% | 100.0% | 0.04 |

*Note: To evaluate concordance, we included participants who had valid EHR and survey data for the target phenotype. EHR prevalence was defined using phecodes, for cases (having > 2 ICD codes included in the relevant phecode) and controls (0 ICD codes). Those with only 1 ICD code for the relevant phecode were excluded.*

Across all psychiatric conditions, the survey was more sensitive at detecting EHR-identified cases than the EHR was at detecting survey-identified cases, and for several phenotypes this disparity was especially large (**Table 3**). For lifetime suicide attempt, the survey captured 84.8% of EHR-identified cases, whereas the EHR captured only 2.3% of survey-reported cases.

### Characteristics of survey- and EHR-discordant versus concordant cases

We compared demographic, social, and healthcare utilization characteristics for cases defined by both survey and EHR data vs those identified by survey-only or EHR-only. As an example, MDD cases identified by both the survey and EHR tended to have more severe presentations than cases identified by one method as reflected in higher current PHQ-9 scores, more reported help-seeking for MDD, more prescribed medications for MDD, earlier age of first onset, and more frequent MDD episodes (**Table 4**). In addition, they tended to report greater help-seeking and have more psychiatric comorbidities based on survey or EHR. When comparing survey-only versus EHR-only cases, participants identified via survey only tended to be younger, with a greater proportion of female and/or Asian participants, suggesting potential under-presentation with MDD by these participants to healthcare settings.

**Table 4.** Comparison of demographic, psychiatric, and healthcare utilization characteristics of individuals meeting different MDD phenotype definitions.

|  | **Concordant Case** | **Survey Only** | **EHR Only** | **P-Value** |
|---|---|---|---|---|
| N | 6166 | 11895 | 7458 |  |
| Age, mean (SD) | 55.4 (15.0) | 55 (15.6) | 58.8 (15.6) | <0.001 |
| Sex, n (%) |  |  |  |  |
| Female | 4445 (72.1) | 8824 (74.2) | 5074 (68.0) | <0.001 |
| Male | 1683 (27.3) | 3020 (25.4) | 2331 (31.3) |  |
| Not male, not female, prefer not to answer, or skipped | 38 (0.6) | 51 (0.4) | 53 (0.7) |  |
| Self-reported Race, n (%) |  |  |  |  |
| White | 5141 (83.4) | 9639 (81.0) | 6036 (80.9) | <0.001 |
| More than one population | 325 (5.3) | 656 (5.5) | 328 (4.4) |  |
| Black or African American | 246 (4.0) | 479 (4.0) | 422 (5.7) |  |
| Asian | 70 (1.1) | 237 (2.0) | 90 (1.2) |  |
| American Indian or Alaska Native | 28 (0.5) | 81 (0.7) | 49 (0.7) |  |
| Middle Eastern or North African | <20 (0.3) | 40 (0.3) | 24 (0.3) |  |
| Native Hawaiian or Other Pacific Islander | <20 (0.1) | <20 (0.0) | <20 (0.0) |  |
| None Indicated, none of these, prefer not to answer, or skipped | 336 (5.4) | 760 (6.4) | 507 (6.8) |  |
| Self-reported Ethnicity, n (%) |  |  |  |  |
| Not Hispanic or Latino | 5660 (91.8) | 10708 (90.0) | 6784 (91.0) | <0.001 |
| Hispanic or Latino | 385 (6.2) | 920 (7.7) | 483 (6.5) |  |
| None of these, prefer not to answer, or skipped | 121 (2.0) | 267 (2.2) | 191 (2.6) |  |
| Number of Socioeconomic Risk Factors<sup>†</sup> (0-4), mean (SD) | 0.8 (0.8) | 0.7 (0.8) | 0.9 (0.9) | <0.001 |
| PHQ-9<sup>†</sup>, mean (SD) | 9.6 (6.6) | 7.5 (6.2) | 7.8 (6.1) | <0.001 |
| Had Prescribed Medication*, n (%) |  |  |  |  |
| Yes | 4144 (67.2) | 6275 (52.8) | 3955 (53.0) | <0.001 |
| Sought Help*, n (%) |  |  |  |  |
| Yes | 5903 (95.7) | 10400 (87.4) | 5661 (75.9) | <0.001 |
| Age of Onset*, mean (SD) | 22.3 (13.7) | 24.6 (14.7) | 24.4 (15.2) | <0.001 |
| Episodes*, n (%) |  |  |  |  |
| Several | 5478 (88.8) | 9226 (77.6) | 5064 (67.9) | <0.001 |
| One | 593 (9.6) | 2459 (20.7) | 860 (11.5) |  |
| Prefer not to answer | 72 (1.2) | 163 (1.4) | 205 (2.7) |  |
| Psychiatric Comorbidities from Survey, mean (SD) | 2.3 (1.7) | 1.8 (1.6) | 1.9 (2.0) | <0.001 |
| Psychiatric Comorbidities from EHR, mean (SD) | 0.9 (1.1) | 0.2 (0.5) | 0.8 (1.1) | <0.001 |
| Overall EHR Code Count, mean (SD) | 889.2 (1505.6) | 241.3 (563) | 952.7 (1554.8) | <0.001 |

*Note: Percentages are calculated using each group's full sample size as the denominator.*
<sup>†</sup>*The number of socioeconomic risk factors and PHQ-9 scores were also missing for a subset of participants. A participant was classified as missing on the number of socioeconomic risk factors if any of the four component items was missing; complete data on all four items were available for 5,641 (91.5%) in the concordant case group, 10,982 (92.3%) in the survey-only group, and 6,594 (88.4%) in the EHR-only group. PHQ-9 scores were available for 6,140 (99.6%), 11,801 (99.2%), and 7,335 (98.4%), respectively. Participants who completed fewer than 5 of the 9 PHQ-9 items were considered to have a missing PHQ-9 score; for those who completed at least 5 items, missing item scores were imputed using the mean of their completed items.*
*\*Prescribed medication, sought help, age of onset, and number of episodes data were missing for a subset of participants due to branching logic: these items were displayed only to participants who answered "Yes" to at least one of the two depression screening questions ("Have you ever had a time in your life when you felt sad, blue, or depressed for two weeks or more in a row?" or "Have you ever had a time in your life lasting two weeks or more when you lost interest in most things like hobbies, work, or activities that usually give you pleasure?"). For prescribed medication, responses were available for 5,929 (96.2%) individuals in the concordant case group, 9,667 (81.3%) in the survey-only group, and 5,624 (75.4%) in the EHR-only group. For sought help, responses were available for all 6,166 (100.0%) individuals in the concordant case group, all 11,895 (100.0%) individuals in the survey-only group, and 6,204 (83.2%) individuals in the EHR-only group. For age of onset, responses were available for 5,683 (92.2%) individuals in the concordant case group, 10,995 (92.4%) in the survey-only group, and 5,382 (72.2%) in the EHR-only group. For the number of episodes, data were available for 6,143 (99.6%), 11,848 (99.6%), and 6,129 (82.2%) individuals in the concordant case, survey-only, and EHR-only groups, respectively.*

Similar results were observed for the other psychiatric phenotypes (**Supplementary Table 1**), with survey/EHR concordant cases having more psychiatric comorbidities. As with MDD, EHR-only cases for other phenotypes also tended to be older compared to survey-only. In addition, for most phenotypes, EHR-only cases tended to show a higher number of socioeconomic risk factors (e.g., unemployment, lower educational attainment, lower income, lack of insurance), except for ADHD and OCD. On the other hand, survey-only cases consistently tended to have lower total EHR utilization, with EHR-only cases having ∼2-3 times higher total EHR codes compared to survey-only cases.

### Genetic validation of survey and EHR-based MDD

Finally, we utilized available genomic data to examine whether survey- and EHR-defined cases are comparable to other large-scale cohorts with respect to their heritability and genetic similarity. We focused on MDD for this analysis because it is a common condition and large-scale genomic data are available from other sources^13^. Both survey- and EHR-defined MDD showed significant SNP-based heritability on the liability scale, assuming a population prevalence of 15% (survey h2 = 0.045, s.e. 0.013; EHR h2 = 0.073, s.e. 0.007). These estimates are comparable to the SNP-based heritability observed in the largest available MDD genome-wide association study (GWAS) by the Psychiatric Genomics Consortium (PGC) (h2 = 0.084, s.e. 0.007)^13^. The genetic correlation between survey- and EHR-defined MDD was also indistinguishable from 1.0 (rg=1.01, P = 2 × 10⁻⁹). In addition, each showed significant genetic correlations with the PGC MDD European ancestry GWAS^13^: survey rg=0.99, P = 1 × 10⁻¹¹; EHR rg = 0.92, P = 1 × 10⁻¹²⁴. Neither of the GWASs showed any genome-wide significant hits (P < 5 × 10⁻⁸), likely due to the small sample sizes (genomic loci containing SNPs at P < 1 × 10⁻⁵ are reported in **Supplementary Table 2-3**). The most strongly associated SNP for survey-based MDD was rs11252451 (P < 1 × 10⁻⁶), whose locus has previously been associated in the GWAS Catalog with lung function, cognitive and executive function, and mathematical ability. For EHR-based MDD, the most strongly associated SNP was rs4936278 (P < 8 × 10⁻⁸), whose locus has previously been associated with depression, anxiety, depressive symptoms, neuroticism, schizophrenia, alcohol use disorder, smoking behaviour, educational attainment, and well-being. To leverage the diverse populations included in All of Us, we also conducted cross-ancestry GWAS for both survey- and EHR-defined MDD. No genome-wide significant hits (P < 5 × 10⁻⁸) were identified, again likely due to limited sample size. Genomic loci containing SNPs at P < 1 × 10⁻⁵ are reported in **Supplementary Table 4-5**.

## Discussion

The Mental Health and Well-Being (MHWB) surveys deployed in the *All of Us* Research Program offer rich mental health survey data that are now available for more than 100,000 participants. This cohort with linked genomic and phenotypic data matches the size reported for other premier research cohorts, such as the UK Biobank’s mental health survey. This overview study describes several key findings with respect to the characteristics of 10 major mental health phenotypes captured in the MHWB surveys.

First, respondents to the MHWB surveys were not fully representative of the underlying *All of Us* cohort, with respondents more likely to have higher socioeconomic status. Similar selection bias for mental health surveys has been observed in the UK Biobank^23^. Given this, researchers using the MHWB survey data may wish to apply methods, such as inverse probability weighting, to adjust for ascertainment bias as we have demonstrated previously^30^. This could involve constructing models of survey participation based on sociodemographic characteristics, generating inverse probability weights from derived propensities of participation, and including those weights when conducting analyses with survey-related variables. This, with other key methodological considerations and recommended strategies for working with the MHWB survey data, are summarized in **Table 5**. Importantly, the prevalence estimates reported here describe MHWB survey respondents, a self-selected subset of All of Us participants who differ systematically from nonrespondents (**Table 1**). Findings should not be interpreted as prevalence estimates of suicidal ideation, or of other psychiatric conditions, in the broader *All of Us* cohort or the U.S. general population. For studies seeking population-level estimates, researchers may consider approaches such as inverse probability weighting to address differential survey participation, as summarized in **Table 5**, or rely on other nationally representative datasets.

**Table 5.**
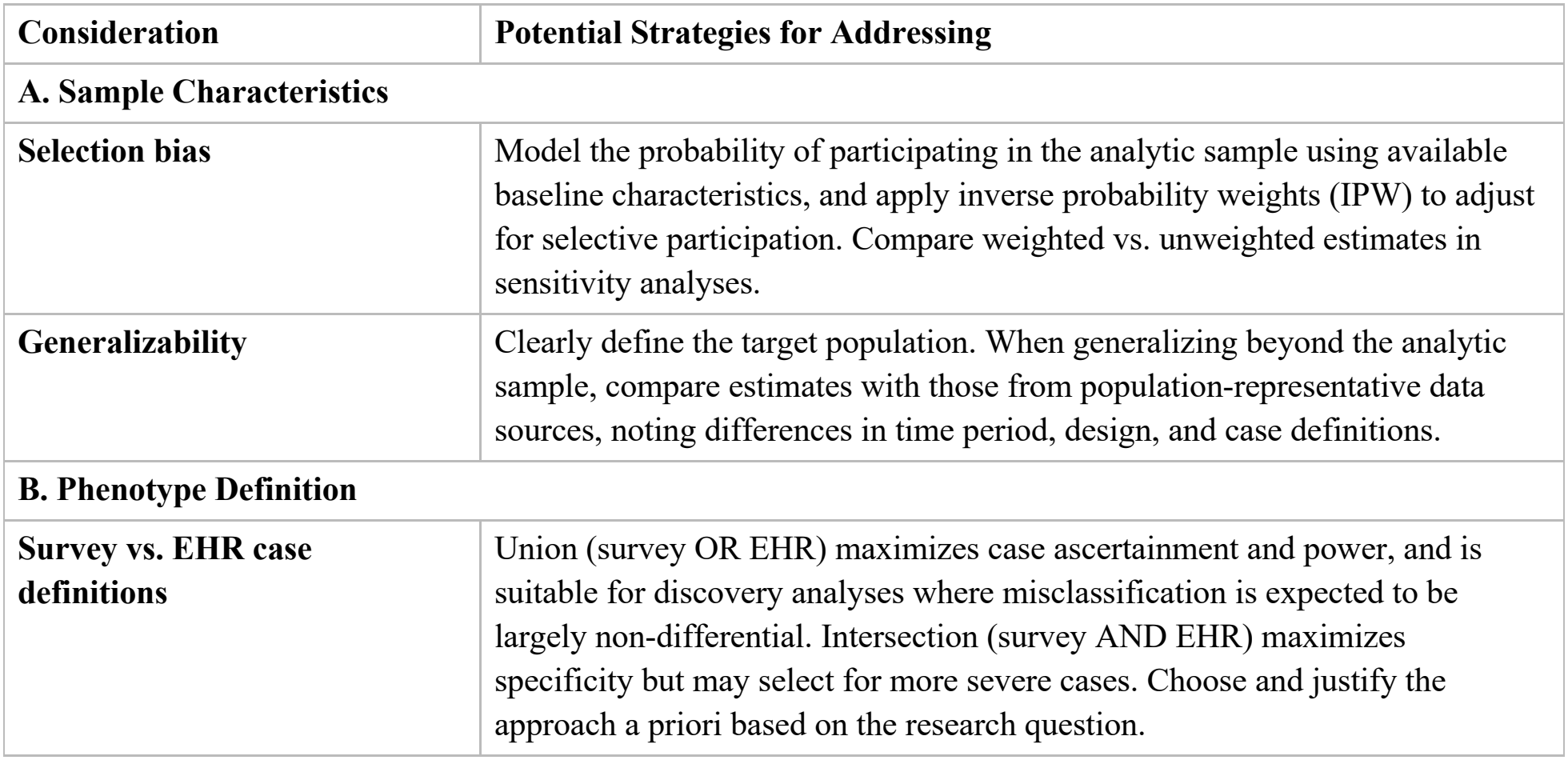
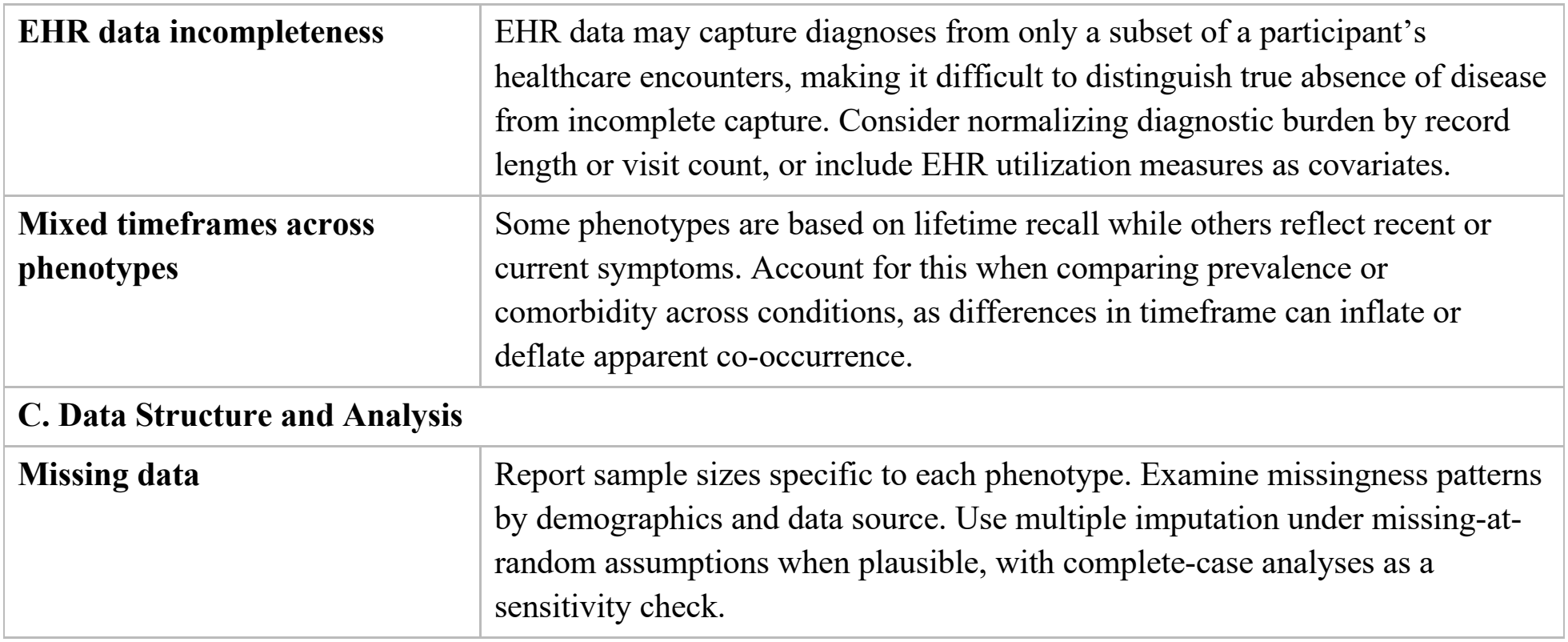
Methodological Considerations for Using MHWB Survey Data.

Second, the prevalence of the 10 survey-assessed mental health conditions consistently exceeded, for the majority of phenotypes, rates previously reported in both the UK Biobank mental health survey and U.S. probability samples. The difference was especially marked for lifetime suicidal ideation and suicide attempt, which substantially exceeded survey-based estimates from the external cohorts included in **Table 2**. The reasons for this difference remain uncertain, with several potential explanations. First, some external estimates are substantially older (e.g., NCS-R data were collected approximately two decades earlier) and may not reflect more recent patterns. Second, measurement approaches differ across studies. For example, the UK Biobank assessed suicidality using different items, measuring thoughts of self-harm and passive suicidal ideation (e.g., thoughts of life not being worth living), none of which map directly onto the MHWB suicidal ideation item (thoughts of killing oneself). Another UK Biobank item, endorsed by 12.6% of respondents, asked “Have you contemplated harming yourself (for example by cutting, biting, hitting yourself or taking an overdose)?” but this could include non-suicidal self-injury. In this sense, it is difficult to directly compare endorsement rates across studies. Third, there may be differences in the underlying study populations. For example, UK Biobank has a documented healthy-volunteer bias, which may contribute to lower rates of psychiatric symptoms and lifetime suicidality. However, the present study cannot determine which, if any, of these explanations account for the observed differences or their relative contributions.

Third, among *All of Us* participants with both survey and EHR data, concordance of disorder rates was low (Cohen’s Kappa ≤0.27). Several reasons may account for the greater frequency of cases identified by survey than via EHRs. The first explanation is that self-report measures may detect undiagnosed illness not captured in EHRs. For example, the more than 10-fold higher frequency of lifetime suicide attempt reported on the survey compared with the EHR could reflect suicide attempts for which participants did not seek medical attention. Participants may be more willing to disclose sensitive experiences through a self-administered research survey than to medical providers, while mistrust of healthcare systems or differences in interactions with medical providers may contribute to lower reporting or documentation in EHRs. Disparities in suicide attempt rates between self-report and EHR have been observed in prior studies^32^. Other studies have also shown discordance between survey and EHR measures of mood and anxiety disorders, with generally higher rates of case prevalence obtained by self-report survey^33–34^. The second explanation is that EHRs may show incomplete capture of diagnoses. For most participants, records are limited to the health system where they were enrolled into *All of Us*. Internal program data (personal correspondence with *All of Us* research staff, 2025) indicate that AoU primarily receives EHR data from outpatient primary care settings, but some conditions may be more frequently documented in emergency or other hospital-based settings and thus under-documented.

MDD cases identified by only one data source differed systematically from those identified by both. Concordant cases had the highest symptom severity, earliest age of onset, and greatest psychiatric comorbidity, with similar patterns across other phenotypes (**Table 4**, **Supplementary Table 1**). Survey-only cases were the youngest and carried roughly a quarter as many diagnostic codes as either other group, consistent with lower overall engagement with the health system. EHR-only cases were the oldest, had extensive medical records, and had the highest number of socioeconomic risk factors. Regarding socioeconomic risk factors, we used a simple unweighted count of four individual-level indicators from the Basics survey, which is administered to all participants at enrollment, allowing us to compare MHWB respondents and non-respondents. The Basics Survey was not intended to be a social deprivation assessment but includes items related to socioeconomic variables on the full cohort, ensuring adequate representation of different underrepresented populations. Our analyses are meant to characterize the prevalence and representativeness of MHWB responses compared to the full cohort and to EHR-based phenotypes rather than addressing broader structural and social factors that might impact mental health.

Overall, our results suggest that the MHWB survey and EHR data do not fully overlap in identified cases, with a larger number captured by the MHWB surveys. Unfortunately, it is unclear which method should be considered “ground truth”. For studies prioritizing case ascertainment (e.g., GWAS and PRS discovery), researchers may wish to use a union phenotype (survey *or* EHR), where non-differential misclassification reduces power but does not introduce systematic bias. For studies prioritizing diagnostic specificity (e.g., disease severity, suicide attempts, or treatment response), an intersection phenotype (survey *and* EHR) may be preferable, though our results suggest that cases defined using both the survey and EHR exhibit greater severity and are not representative of all cases.

Fourth, at least in the case of MDD, we found that phenotypes captured by either survey or EHR exhibited SNP-based heritability comparable to that reported in prior large-scale genomic studies. In addition, our MDD phenotypes (both survey- and EHR-based) were strongly genetically correlated (rg > 0.92) with those represented in the largest MDD GWAS which included a mixture of clinically-diagnosed and self-reported assessments. Recent studies by Cai and colleagues in the UK Biobank have found that depression phenotyping methods exhibit different SNP heritabilities and may index different biological substrates^35^. Of note, in the UK Biobank, the genetic correlation between survey-based lifetime MDD and ICD10-defined depression (based on the presence of a single depression ICD code) was lower (rg = 0.65, s.e. = 0.08) than our estimate for the *All of Us* MHWB survey and EHR data (rg = 1.0, s.e. = 0.17). We also find that the MHWB survey-defined MDD is strongly genetically correlated (rg = 0.99, s.e. = 0.15) with major depression as defined in independent large-scale GWAS data. Overall, these findings provide genetic validation for lifetime depression phenotypes derived from both the *All of Us* MHWB survey and EHR and support their suitability for future genetic studies of depression. In addition, as demonstrated for the UK Biobank, integration of survey and EHR data may further enhance the power of genetic analyses^36–37^. We emphasize that depression is highly polygenic, with risk distributed across thousands of common variants of individually small effect; our heritability estimates describe population-level variance and are not suitable for individual-level risk prediction or clinical use.

This study has several limitations. First, we focused on the prevalence of 10 common psychiatric phenotypes that are readily ascertained from both the survey and EHR data; however, the MHWB surveys also have additional data on the course of these conditions as well as other phenotypes including personality traits and exposure to adversity or trauma that were not the subject of our analyses. The MHWB survey largely captures lifetime prevalence rather than incidence due to its cross-sectional design. The MHWB survey has only been administered once to date, which limits establishing temporal ordering of reported outcomes. Second, genetic validation analyses were restricted to MDD, the phenotype with genetic analyses in other datasets; future analyses are warranted to examine whether similar results apply to other phenotypes. Additionally, interpretation of the genetic correlation results should be considered in light of the limitation that we relied on the European-ancestry GWAS results for primary analyses. Standard methods for estimating genetic correlations, LDSC, require ancestry-matched LD reference panels and therefore cannot be reliably applied to summary statistics from pooled cross-ancestry GWAS. Consequently, our genetic correlation findings should be interpreted primarily in the context of European-ancestry populations, and their generalizability to other ancestral groups may be limited. This limitation underscores the need for future studies using ancestry-specific LD reference panels and adequately powered multi-ancestry GWAS to assess whether the observed genetic correlation between survey and EHR-based depression is consistent across diverse populations. Our results do not indicate the relative contribution of genetic versus social factors in any group. Third, representativeness of the survey participants in relation to both the full *All of Us* cohort, and the broader US population, remains a limitation shared with many volunteer-based mental health survey cohorts. This suggests that adjustments may be needed to account for volunteer bias to fully represent all *All of Us* participants or the US more broadly. Fourth, the reasons for the comparatively high prevalence of suicidal ideation among MHWB respondents remain uncertain. Differences in measurement, study period, respondent selection, interpretation of survey items, and greater willingness to disclose mental health information on a research survey compared to directly with healthcare providers, but these explanations remain hypotheses that cannot be evaluated directly in the present study. Fifth, because standardized diagnostic interviews were not conducted, combined with the limited number of questions available per condition, these do not represent clinical diagnoses but rather case definitions based on working criteria for clinical significance that would be consistent with definitions applied for genetic or epidemiological studies. Relatedly, our retrospective design cannot fully distinguish symptoms that pertained to persistent disorders versus shorter-term situational responses, as long as participants met the established symptom, duration, and impairment criteria. In addition, symptoms arising from acute life events are not incompatible with meeting criteria for MDD; for example, DSM-5 removed the bereavement exclusion that had been present since DSM-III^38^, such that an episode meeting full symptom, duration, and impairment criteria is not disqualified by onset following a bereavement-related stressor.

In conclusion, the *All of Us* MHWB surveys provide a broad range of mental health data for more than 100,000 participants to date. Among respondents, psychiatric conditions and suicide-related behaviors were common and associated with substantial comorbidity. Rates of psychiatric disorder observed on the MHWB surveys exceeded those documented in EHRs and concordance between the two data sources was low suggesting that they provide complementary information. Integration of survey- and EHR-based mental health data may enhance diagnostic validity and power for epidemiologic and genetic studies.

## Data Availability

The data analyzed in this study were obtained from the National Institutes of Health All of Us Research Program, Curated Data Repository (CDR) version 8, Controlled Tier. Individual-level data are not publicly available due to participant privacy protections and data use restrictions. These data are accessible to authorized researchers through the All of Us Researcher Workbench (https://www.researchallofus.org).

## Acknowledgments

We gratefully acknowledge the *All of Us* participants for their contributions, without whom this research would not have been possible. We also appreciate *All of Us* staff and consortium members who helped administer the mental health survey and with participant enrollment and retention. This research was supported by OT2OD037638. The *All of Us* Research Program is supported by the National Institutes of Health, Office of the Director: Regional Medical Centers: 1 OT2 OD026549; 1 OT2 OD026554; 1 OT2 OD026557; 1 OT2 OD026556; 1 OT2 OD026550; 1 OT2 OD 026552; 1 OT2 OD026553; 1 OT2 OD026548; 1 OT2 OD026551; 1 OT2 OD026555; IAA #: AOD 16037; Federally Qualified Health Centers: HHSN 263201600085U; Data and Research Center: 5 U2C OD023196; Biobank: 1 U24 OD023121; The Participant Center: U24 OD023176; Participant Technology Systems Center: 1 U24 OD023163; Communications and Engagement: 3 OT2 OD023205; 3 OT2 OD023206; and Community Partners: 1 OT2 OD025277; 3 OT2 OD025315; 1 OT2 OD025337; 1 OT2 OD025276.

## Supplementary Methods

### Ten primary phenotype definitions

**Supplementary Table.**
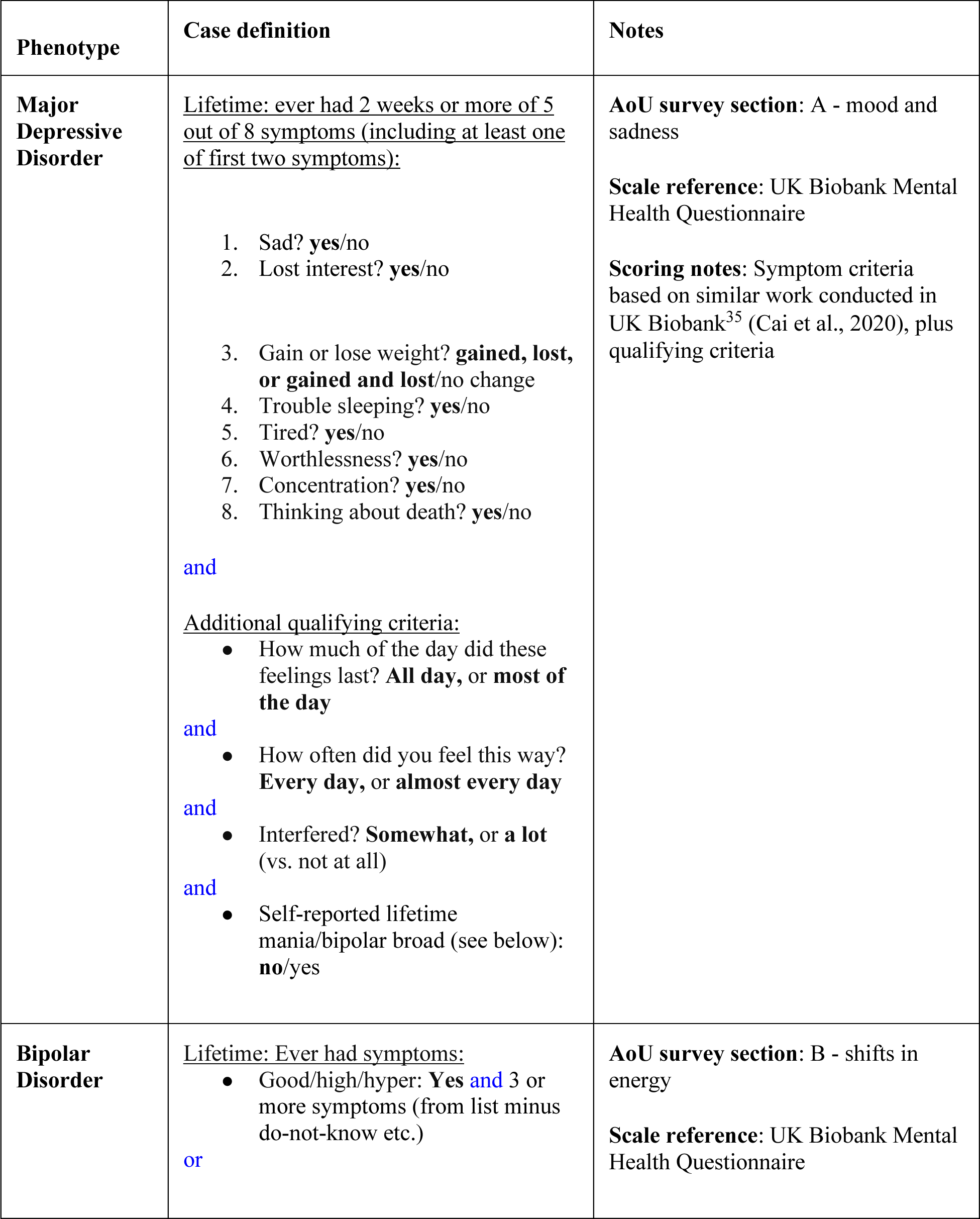
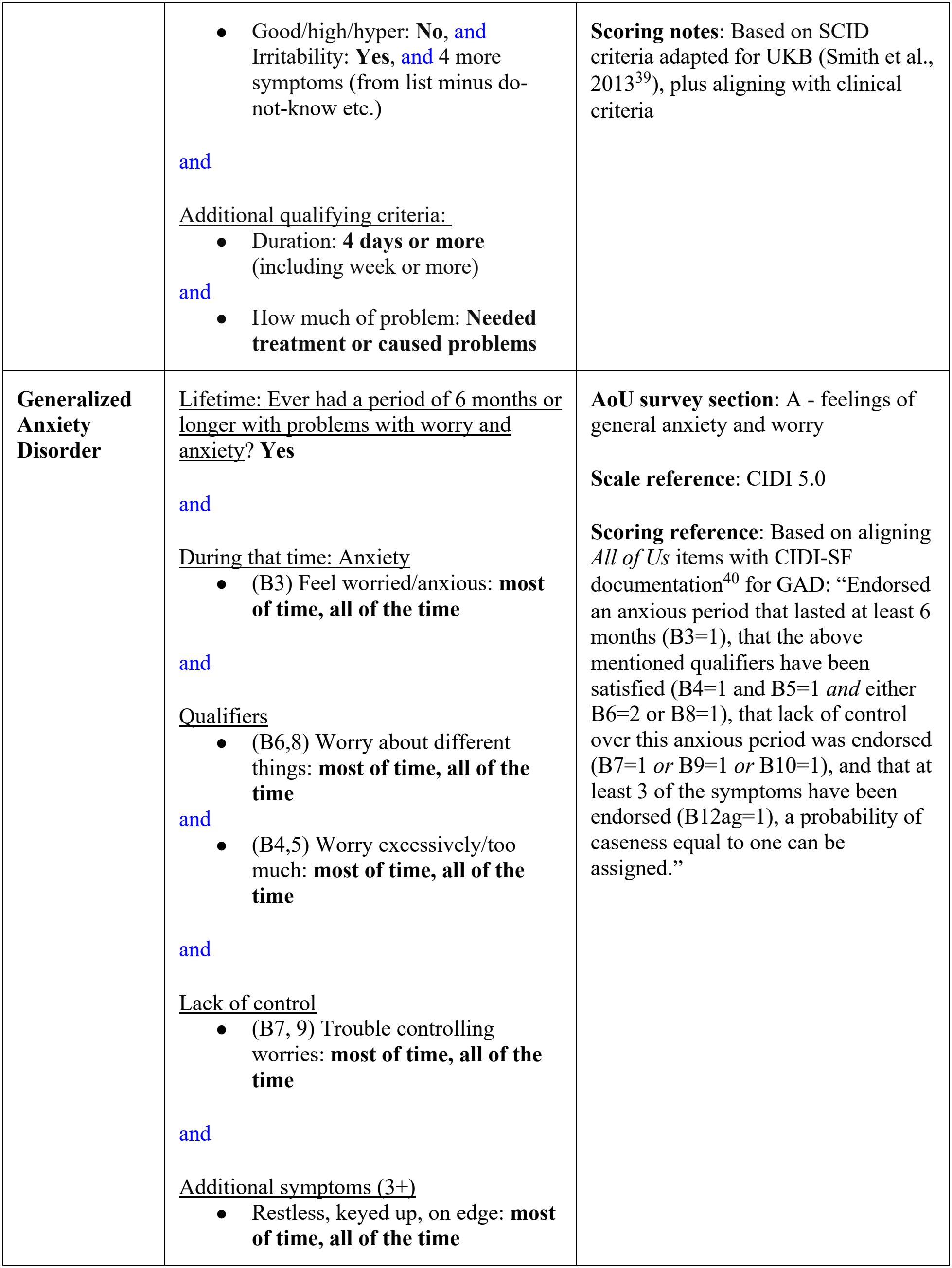
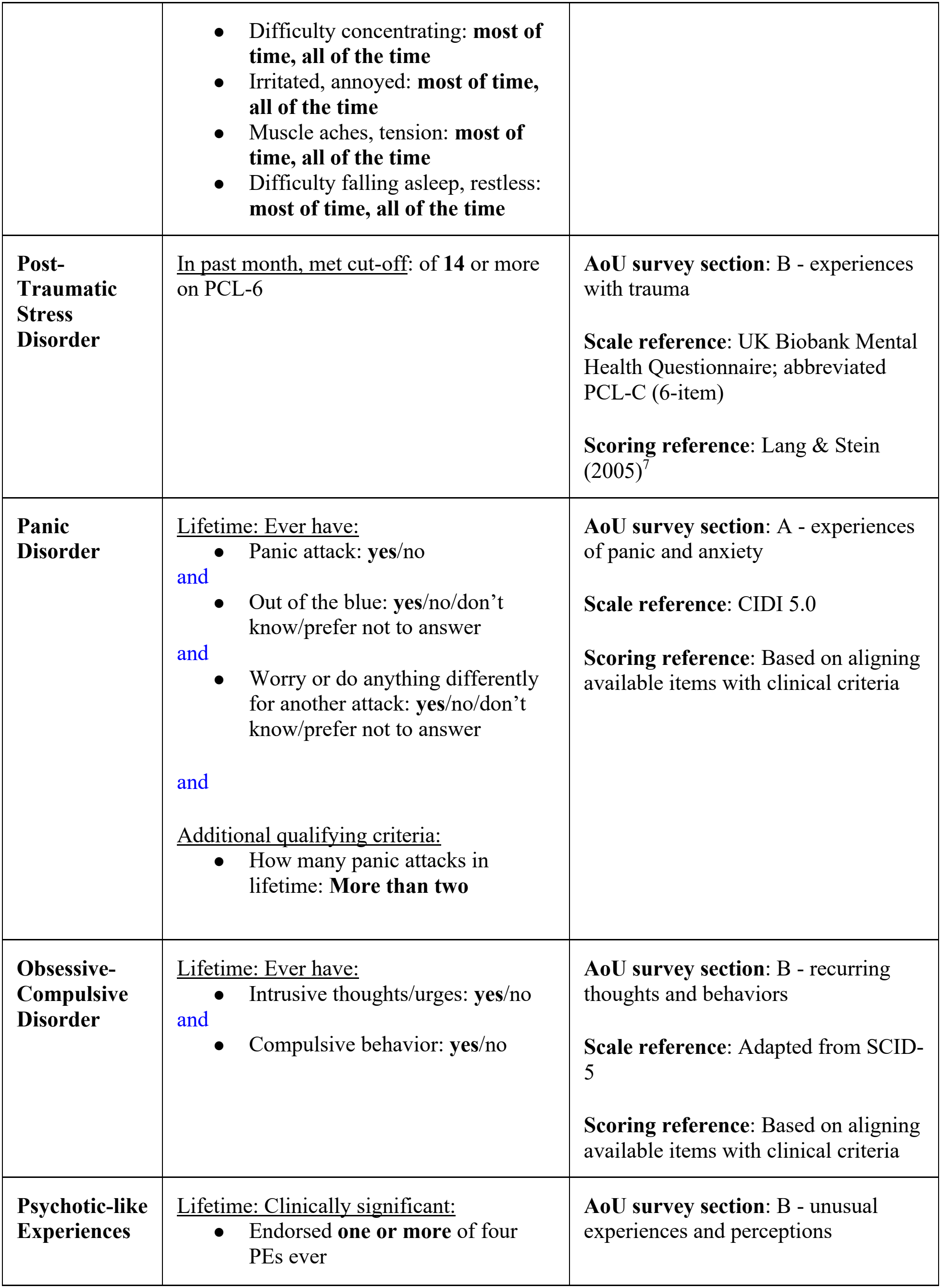
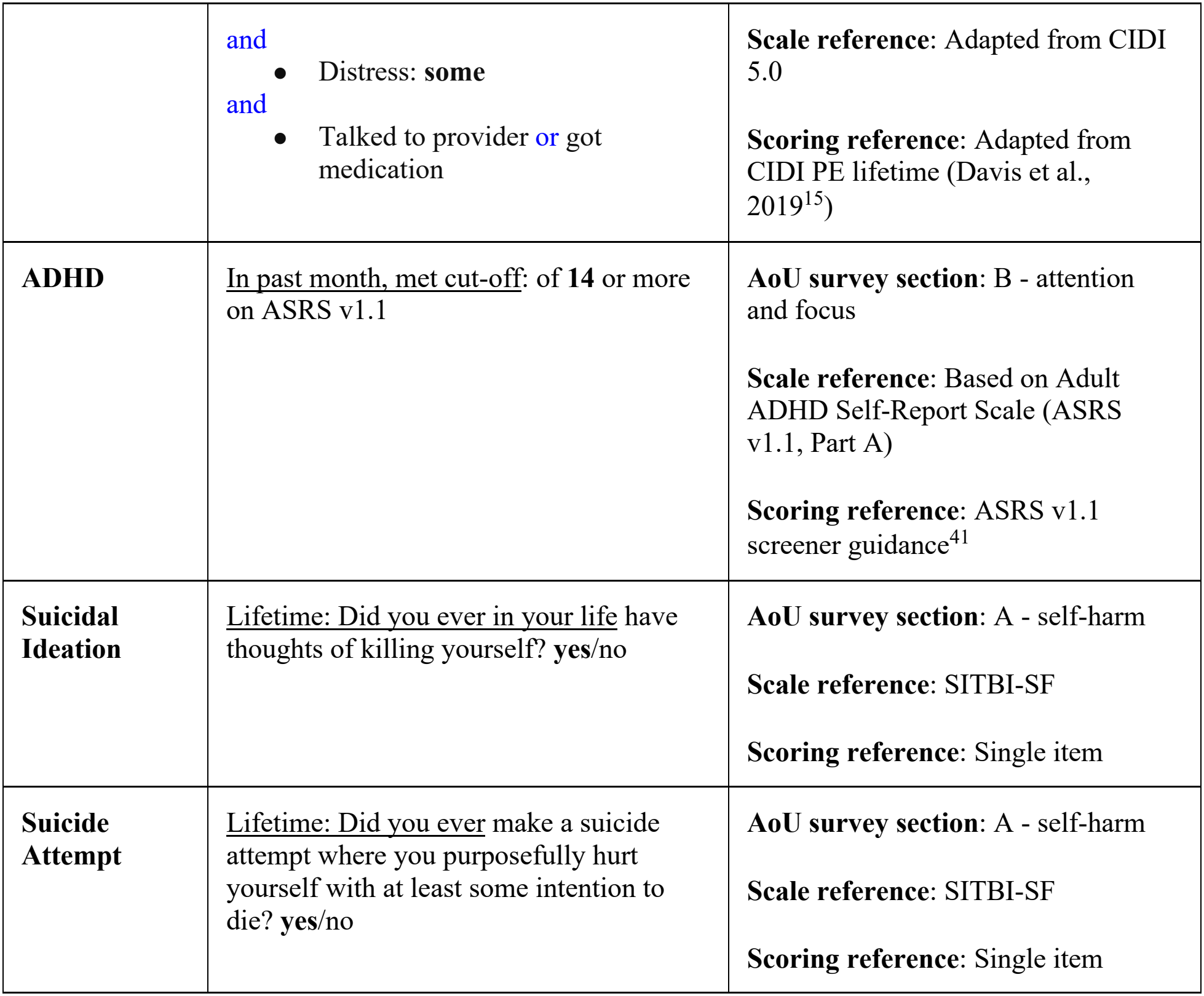

